# Intravenous N-acetylcysteine for term perinatal asphyxia in Nigeria: a multicentre, double-blind, randomised, placebo-controlled pilot trial

**DOI:** 10.64898/2026.12.19.26371019

**Authors:** Victor Ayodeji Ayeni, Iyabode Olabisi Florence Dedeke, Tinuade Adetutu Ogunlesi, Adesola Olubunmi Adekoya, John Osaigbovoh Imaralu, Adebayo Adekunle Akadri, Akinmade Adepoju, Adesola Oyelese, Kolawole Sunday Oritogun, Olumide Adetokunbo Abiodun, Oluwaseun Abiodun Anifowose, Mary Umoh Thompson, Adetola Olabisi Daini, Faith Chidiebube Ogbonnaya, Olusoji Edward Jagun, Adewale Mukaila Alayo, Idayat Omobolaji Oguntade, Omotayo Felicia Salami, Oluwole Fiwawola Olatunji, Fatai Adekunle Gbadebo, James Kweku Renner

## Abstract

**Objective:** To evaluate safety, feasibility, neurological recovery, and quantitative cranial ultrasonography outcomes of standalone intravenous N-acetylcysteine (NAC) in term perinatal asphyxia under normothermic care.

**Design:** Multicentre, double-blind, placebo-controlled Seed-phase randomised pilot trial.

**Setting:** Six referral hospitals in Ogun State, Nigeria.

**Patients:** Ten inborn term neonates (≥37 weeks, ≥2,500 g) with blood-gas-confirmed perinatal asphyxia and normal birth G6PD screening.

**Interventions:** Randomised 1:1 to intravenous NAC 25 mg/kg every 12 hours for six doses (n=5) or saline placebo (n=5), started within 4–6 hours alongside normothermic care.

**Main outcome measures:** Survival, haemodynamic and prothrombin time (PT) safety, daily Thompson scores, quantitative transfontanelle ultrasonography (Days 3, 8–14, and 1 month), and Days 8–14 brain MRI.

**Results:** All 10 neonates survived (0% mortality; 95% CI 0.0%–30.8%) without refractory hypotension or bleeding. One NAC neonate had transient saline-responsive low MAP (61 hours); one placebo neonate had asymptomatic PT prolongation (40.9 s at 35 hours) halting doses 4–6. Median days to Thompson score ≤1 (2.0 vs. 5.0) and normal suckling (1.0 vs. 3.0) favoured NAC, with 0/5 vs. 2/5 marked Days 2–3 rebounds (p=0.4444). At 1 month (n=9), NAC preserved higher cortical echogenicity (55.74 vs. 38.09 greyscale units; difference +17.65, 95% CI +2.31 to +32.99; permutation p=0.0317; Day 3–adjusted ANCOVA p=0.0452; P[benefit]=98.5%) and lower per-protocol basal ganglia-to-cortex ratio (1.96 vs. 3.11; p=0.0286).

**Conclusions:** Standalone intravenous NAC was safe and feasible under normothermic Nigerian care, showing 1-month cortical preservation to inform a multicentre proof-of-concept trial with 12–24-month neurodevelopmental follow-up.

**What is already known on this topic:**

- Perinatal asphyxia remains a leading cause of neonatal death and childhood disability in sub-Saharan Africa, where therapeutic hypothermia is rarely feasible and increased mortality in the multicentre HELIX trial in low- and middle-income settings.
- Intravenous N-acetylcysteine (NAC) crosses the neonatal blood–brain barrier and replenishes brain glutathione, but prior human HIE studies evaluated NAC only alongside therapeutic hypothermia in high-income settings.

**What this study adds:**

- Standalone intravenous NAC (25 mg/kg every 12 hours for six doses) under standard normothermic care across Nigerian referral hospitals achieved 100% survival with zero drug-attributable refractory hypotension, coagulopathy, or bleeding.
- At 1 month of age, NAC-treated neonates demonstrated significantly higher quantitative cortical echogenicity and lower per-protocol basal ganglia-to-cortex ratios on cranial ultrasonography than placebo controls, alongside directionally faster bedside Thompson recovery.

**How this study might affect research, practice or policy:**

- This Seed-phase pilot validates an active bedside haemodynamic and coagulation safety bundle, identifies the accrual bottleneck of an inborn-only cord blood-gas pathway, and provides empirical ANCOVA variance benchmarks (9–19 evaluable neonates per arm for 1-month quantitative neuroimaging) to inform an expanded hub-and-spoke proof-of-concept trial incorporating 12–24-month neurodevelopmental outcomes.

## Introduction

Perinatal asphyxia – impaired gas exchange or blood flow around delivery causing persistent hypoxaemia, hypercarbia, and metabolic acidosis – remains a major cause of neonatal mortality and acquired childhood disability worldwide [1–3]. Sub-Saharan Africa bears almost half of global asphyxia deaths, and Nigeria, with a neonatal mortality rate of 33 per 1,000 live births and a large birth cohort, carries a substantial share [2,4]. Hospital studies across South-Western and South-Eastern Nigeria consistently document high mortality and neurological morbidity among term newborns admitted with perinatal asphyxia and hypoxic-ischaemic encephalopathy (HIE) [5,6]. Although delivery-room resuscitation remains foundational, only 50.7% of Nigerian births are attended by a skilled birth attendant and 49.0% occur in health facilities, leaving many newborns exposed to prolonged intrapartum hypoxia [7].

In high-income neonatal intensive care units (NICUs), therapeutic hypothermia is the standard neuroprotective therapy for moderate-to-severe encephalopathy [8]. Across most Nigerian public hospitals, however, servo-controlled cooling equipment, uninterrupted electricity, and intensive nursing ratios remain unavailable. More importantly, the multicentre HELIX trial in South Asia showed that whole-body cooling did not reduce death or disability in low- and middle-income settings and increased mortality [9], a finding reinforced by meta-analysis [10]. In our recent systematic review of pharmacologic neuroprotective agents tested without hypothermia in low- and lower-middle-income countries, only one of twelve randomised trials came from Africa, and none evaluated intravenous N-acetylcysteine (NAC) [11]. Identifying an affordable, heat-stable agent usable alongside standard normothermic care is therefore an urgent priority.

Following intrapartum hypoxia-ischaemia and resuscitation, secondary neuronal injury evolves over 6 to 72 hours through excess reactive oxygen species, mitochondrial dysfunction, excitotoxicity, and neuroinflammation [12]. N-acetylcysteine is an accessible intravenous thiol that crosses the blood–brain barrier, supplies rate-limiting L-cysteine for glutathione synthesis, scavenges free radicals, and suppresses redox-sensitive inflammation [13]. Early-phase North American studies showed that intravenous NAC (25–40 mg/kg/dose every 12 hours) is well tolerated in neonates with chorioamnionitis or HIE and rapidly replenishes basal ganglia glutathione on magnetic resonance spectroscopy (MRS) [14–16]. Because those HIE studies combined NAC with therapeutic hypothermia without a randomised placebo arm, it remains unknown whether standalone intravenous NAC given within 4–6 hours under normothermic African NICU care is safe, feasible, and beneficial.

We conducted the Seed phase of a six-centre, double-blind, randomised, placebo-controlled trial of intravenous NAC in Ogun State, Nigeria (PACTR202409657658949). Normative plasma redox profiles in healthy Nigerian term newborns and longitudinal biochemical pharmacodynamics are reported separately. Here, we report clinical safety, neurological recovery, neuroimaging, and operational feasibility outcomes of the randomised cohort: (1) bedside haemodynamic and coagulation safety and protocol adherence; (2) survival to discharge and daily Thompson Encephalopathy Score recovery; (3) quantitative transfontanelle cranial ultrasonography and Days 8–14 brain MRI; and (4) empirical neuroimaging variance benchmarks to inform a proof-of-concept scale-up trial.

## Methods

### Study design, setting, and ethical oversight

This completed Seed phase was part of a prospectively registered, multicentre, parallel-group, double-blind, placebo-controlled randomised trial (PACTR202409657658949) across six public and faith-based referral hospitals in Ogun State, Nigeria: Babcock University Teaching Hospital (BUTH), Ilishan-Remo; Olabisi Onabanjo University Teaching Hospital (OOUTH), Sagamu; Federal Medical Centre (FMC), Abeokuta; Sacred Heart Hospital (SHH), Lantoro, Abeokuta; Oba Ademola Maternity Hospital (OAH), Ijemo, Abeokuta; and State Hospital (SHA), Ijaye, Abeokuta. Reporting adheres to CONSORT pilot [17] and CONSORT 2025 guidance [18]. Ethical approvals were obtained from the Ogun State Health Research Ethics Committee (OGHREC/467/2025/931/APP; covering all six sites) and institutional HRECs at BUTH (BUHREC 007/25NB), OOUTH (OOUTH/HREC/04/0015/E259/2025AP), FMC Abeokuta (FMCA/470/HREC/01/2025/76), and SHH (SHH/EC/EA/01/04/25). Written proxy informed consent was obtained before enrolment, with all study medications, diagnostics, neuroimaging, and follow-up transport funded at zero cost to families. Recruitment ran from 16 March to 29 October 2026 (asphyxiated neonates enrolled 22 April to 1 October 2026; 1-month follow-up completed 1 November 2026). Screening closed on 10 November 2026 on a pre-planned administrative grant date, blind to outcomes, to inform a statewide proof-of-concept trial; database lock and unblinding occurred in November 2026.

### Participants, randomisation, and blinding

Eligible participants were inborn term neonates (37–42 completed weeks; birth weight ≥ 2,500 g) meeting at least two of three perinatal asphyxia criteria: (i) 5-minute Apgar score ≤ 5; (ii) positive-pressure ventilation (PPV) for ≥ 2 minutes at birth; or (iii) umbilical cord or early blood gas within 60 minutes showing pH ≤ 7.00, base excess ≤ −12 mmol/L, or lactate > 10.0 mmol/L (EDAN i15, EDAN Instruments, Shenzhen, China). All candidates underwent birth glucose-6-phosphate dehydrogenase (G6PD) screening (STANDARD G6PD, SD Biosensor, Suwon, South Korea). Exclusions were clinical chorioamnionitis, early-onset sepsis or maternal TORCH infection, peripartum maternal systemic antioxidants or chronic corticosteroids, inherited bleeding disorders, G6PD deficiency (< 4.8 U/g Hb), pre-dose coagulopathy (prothrombin time [PT] > 18 s) or hypotension (mean arterial blood pressure [MAP] < 40 mmHg), major congenital malformations, meconium aspiration syndrome, maternal HBsAg or HIV positivity, or absent written consent. Fifty-two healthy term newborns (51 assayed) were enrolled concurrently as a non-randomised biochemical reference cohort and are reported elsewhere.

Eligible asphyxiated neonates were randomised 1:1 to intravenous NAC or placebo using a centrally held, computer-generated variable permuted-block sequence (blocks of 4 and 6) maintained independently of clinical care. Site teams telephoned the central allocator, who instructed the managing hospital pharmacist directly to dispense identical syringes labelled solely with the study code and log assignments securely. Because reconstituted NAC is stable for 24 hours, the first preparation supplied Doses 1–3 and a second supplied Doses 4–6. Parents, clinicians, nurses, radiologists, and analysts remained blinded until database lock.

### Interventions, bedside safety monitoring, and outcome measures

Before Dose 1 (targeted within 4–6 hours of birth), baseline MAP and capillary heel-prick PT (CoaguChek XS / Pro II, Roche Diagnostics) were verified. Neonates received intravenous NAC 25 mg/kg/dose over 60 minutes every 12 hours for six doses or volume-matched 0.9% normal saline on the identical schedule, alongside uniform normothermic supportive NICU care (intravenous fluids, phenobarbitone for clinical seizures, respiratory support, metabolic correction, and graded feeding), as hypothermia was unavailable. Multiparameter monitors tracked MAP 4-hourly through 120 hours and daily until discharge; capillary PT was measured at 0, 24, 72, and 120 hours under Consultant Haematologist oversight. Prespecified stopping rules halted further doses for refractory hypotension (MAP < 40 mmHg unresponsive to two 20 mL/kg saline boluses) or coagulopathy (PT > 18 s), with bedside resuscitation kits and standby fresh frozen plasma (FFP) plus vitamin K_1_ available; infants whose infusions stopped continued scheduled follow-up under the intention-to-treat (ITT) estimand.

Data were captured prospectively in REDCap electronic case report forms. Primary clinical endpoints were survival to discharge (and 1 month) and daily neurological recovery from Days 1–8 (or discharge) via the 9-domain Thompson Encephalopathy Score (range 0–22) [19], including peak score, days to sustained score < 3 and ≤ 1, right-censored normalisation (score = 0), sustained normal suckling, clinical seizures and seizure-free day, length of hospital stay (LOS), and secondary Days 2–3 rebound (a ≥ 3-point surge returning to or exceeding Day 1 severity, audited alongside any positive Days 2–3 increment).

Bedside transfontanelle cranial ultrasonography (TfUSS) was performed on Day 3, Days 8–14, and at 1 month using a single portable unit (SonoScape E2, SonoScape Medical Corp., Shenzhen, China; 4–13 MHz micro-convex probe) with locked gain and time-gain compensation presets across all centres. Four blinded radiology senior registrars transported this unit to managing hospitals for Day 3 and 1-month scans, while the Days 8–14 scan was acquired on the same unit alongside the brain MRI visit at BUTH. Scans evaluated haemorrhage, oedema, ventricular size, anterior cerebral artery resistive index (ACA RI), and standardised coronal greyscale views. Blinded radiologists quantified parenchymal echogenicity (0– 255 greyscale units) off-line in ImageJ/Fiji [20] using standardised regions of interest over the basal ganglia (BG) and cortex to derive BG and cortical echogenicity, Day 3-to-1-month cortical change (ΔCortex_3_D→_1_M), and BG:Cortex ratio [21]. Non-sedated Days 8–14 brain MRI (once transport-stable) was scored qualitatively by blinded radiologists across seven domains: cortex, white matter, basal ganglia, thalami, posterior limb of the internal capsule (PLIC) T1 signal, diffusion-weighted imaging (DWI), and apparent diffusion coefficient (ADC).

### Sample size and statistical analysis

The initial single-timepoint target was 27 neonates per arm based on MRS brain glutathione replenishment data [15], including a 22% attrition buffer for planned 6- and 9-month neurodevelopmental follow-up. Following a blinded midterm re-estimation incorporating empirical within-subject longitudinal correlation (ρ) across four repeated biochemical timepoints (0, 24, 72, and 120 h for reduced glutathione and glutathione peroxidase), the finalised protocol and PACTR202409657658949 specified 14 neonates per arm (28 total). Active Seed-phase screening closed on the administrative funding date at N = 10 randomised neonates (5 NAC, 5 Placebo). Primary analyses followed ITT (N = 10), with Per-Protocol (PP) sensitivity analyses (N = 9: 4 NAC, 5 Placebo) excluding one NAC infant whose maternal HIV exposure emerged post-enrolment. Per CONSORT pilot and 2025 standards [17,18], baseline balance used mean ± SD, median (IQR), and standardised mean differences (SMDs) without baseline p-values. Mortality used exact Clopper–Pearson 95% CIs [22]; binary risk differences used Newcombe–Wilson 95% CIs [23] and two-sided Fisher exact tests. Continuous outcomes used Welch 95% CIs, Hodges–Lehmann shifts, exact Mann–Whitney U tests, exact two-sided permutation tests enumerating every allocation (252 for 5 vs. 5; 126 for 4 vs. 5; 70 for 4 vs. 4) [24], and Bayesian posterior probabilities P(benefit | data) under neutral and sceptical zero-centred shrinkage priors [25]. Recovery times were verified via Kaplan–Meier log-rank tests. For 1-month TfUSS, Day 3–adjusted ANCOVA models were fitted in ITT (n = 9) and PP (n = 8), and observed pooled 1-month cortical SD and Day 3-to-1-month correlation (r) informed an empirical scale-up power table. All p-values are two-sided, nominal, and unadjusted. Analyses were independently verified in IBM SPSS Statistics v31.0 (IBM Corp., Armonk, NY, USA) and R v4.6.1 (R Foundation for Statistical Computing, Vienna, Austria).

### Patient and public involvement

Parents and the public were not directly involved in protocol design; however, parental feedback on inter-hospital MRI transport guided operational plans for the hub-and-spoke scale-up trial. Findings will be shared with site teams and state health stakeholders.

## Results

### Recruitment, protocol adherence, and baseline characteristics

During the Seed window, 25 potentially eligible inborn term neonates with perinatal asphyxia were identified across the six hospitals: 10 were randomised 1:1 to intravenous NAC (n = 5) or placebo (n = 5) across five sites (4 SHH, 3 OOUTH, 1 BUTH, 1 FMC, 1 OAH), while 15 were not randomised – one dropped pre-randomisation for failing to meet ≥ 2 of 3 asphyxia criteria (5-minute Apgar ≤ 5 without PPV ≥ 2 minutes and with normal blood gas), one declined consent, two profound asphyxia deaths before enrolment within 4 hours, and 11 missed through delayed duty-resident notification given infrequent severe inborn presentations (Figure 1). All 10 randomised neonates required PPV ≥ 2 minutes and had blood gases within 5–60 minutes (9 cord, 1 early peripheral). Baseline sex, delivery mode, maternal age, gestational age, pH, base excess, and PT were broadly balanced (Table 1). Reflecting chance variation at N = 10, NAC infants had higher admission lactate (SMD +0.46) and baseline MAP (SMD +0.71), whereas placebo infants began with higher Day 1 Thompson scores (6.6 vs. 4.2, SMD −0.78). Median age at Dose 1 was 6.0 hours in both arms (7/10 within 4–6 hours; 3 at 7 hours, including one NAC infant delayed while replacing expired PT strips). Two minor deviations were retained under ITT: one NAC infant received Doses 1–2 calculated from a wrongly recorded birth weight (2.54 vs. 3.54 kg) before correction from Dose 3, and one NAC infant had post-enrolment maternal HIV exposure (excluded from PP, N = 9).

**Figure 1.**
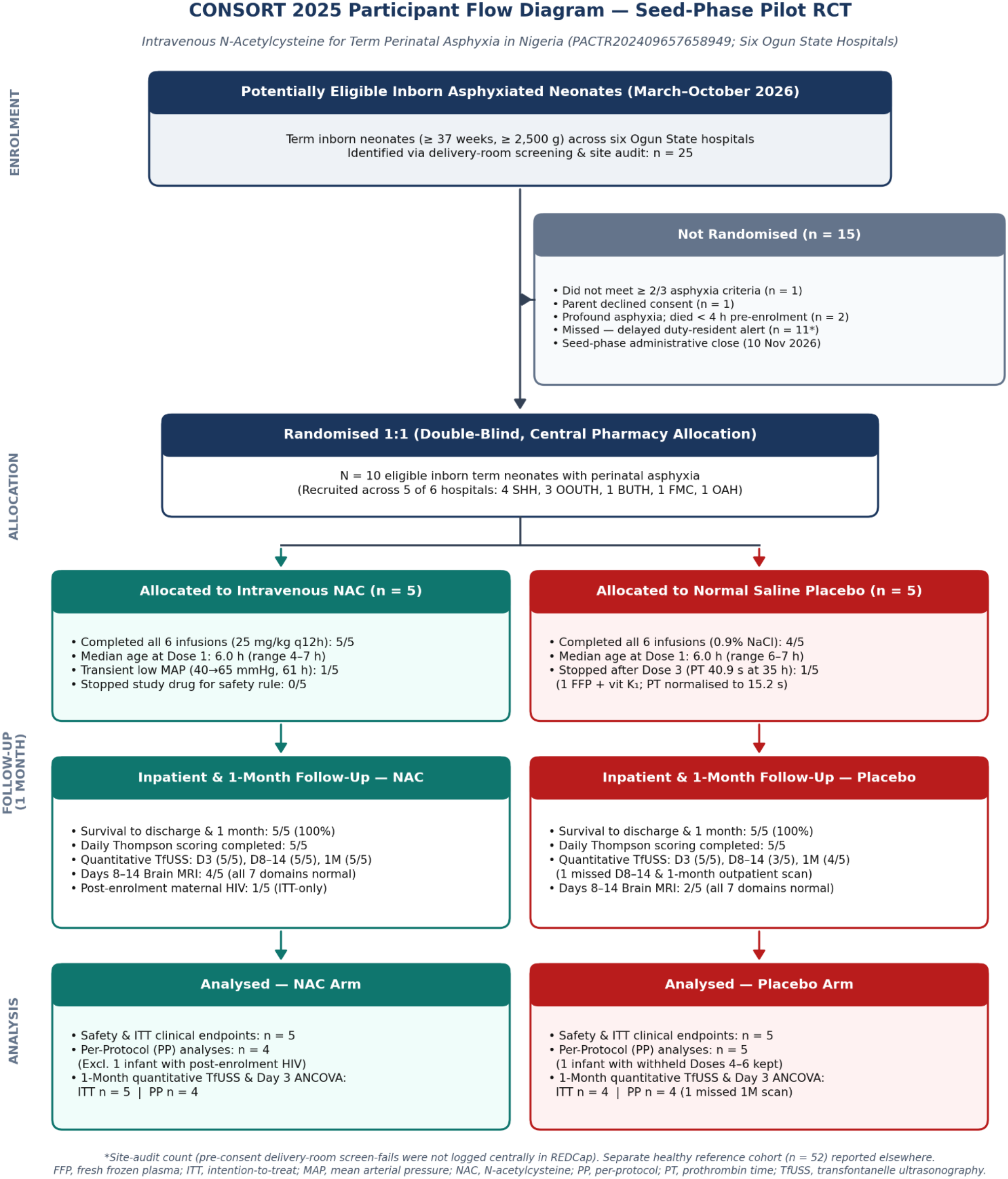
CONSORT 2025 participant flow diagram for the six-centre Seed-phase randomised pilot trial of intravenous N-acetylcysteine versus placebo in term perinatal asphyxia.

**Table 1.** Baseline demographic, resuscitation, blood-gas, and safety characteristics by randomised arm (ITT, N = 10).

| **Baseline Characteristic** | **IV NAC (n = 5)<br>Mean ± SD; Median (IQR)** | **Placebo (n = 5)<br>Mean ± SD; Median (IQR)** | **SMD<br>(NAC − Placebo)** |
|---|---|---|---|
| **Sex, Male / Female, n** | 2 / 3 | 3 / 2 | — |
| **Mode of delivery, Vaginal / Caesarean, n** | 3 / 2 | 3 / 2 | — |
| **Maternal age (years)** | 32.2 ± 4.8<br>34.0 (30.0–35.0) | 33.0 ± 6.0<br>36.0 (32.0–37.0) | −0.15 |
| **Birth weight (g)** | 3309 ± 263<br>3400 (3205–3500) | 3122 ± 572<br>3135 (2600–3625) | +0.42 |
| **Estimated gestational age (weeks)** | 39.4 ± 1.7<br>39.0 (38.0–40.0) | 39.6 ± 1.1<br>40.0 (39.0–40.0) | −0.14 |
| **5-minute Apgar score** | 4.6 ± 0.9<br>5.0 (5.0–5.0) | 4.2 ± 0.8<br>4.0 (4.0–5.0) | +0.46 |
| **Positive-pressure ventilation ≥ 2 min, n (%)** | 5 (100%) | 5 (100%) | — |
| **Time to first blood-gas sample (min)** | 18.8 ± 23.3<br>7.0 (7.0–15.0) | 21.4 ± 17.8<br>20.0 (5.0–30.0) | −0.13 |
| **Age at first study infusion (hours)** | 5.8 ± 1.3<br>6.0 (5.0–7.0) | 6.2 ± 0.4<br>6.0 (6.0–6.0) | −0.41 |
| **Umbilical / early blood pH** | 7.05 ± 0.13<br>7.02 (7.00–7.09) | 7.00 ± 0.15<br>6.99 (6.92–7.00) | +0.39 |
| **Base excess (mmol/L)** | −14.34 ± 4.96<br>−13.70 (−14.70 to −10.80) | −14.76 ± 5.06<br>−17.40 (−18.10 to −12.30) | +0.08 |
| **Admission blood lactate (mmol/L)** | 8.41 ± 2.68<br>9.09 (5.90–10.76) | 6.83 ± 4.05<br>7.00 (3.60–8.33) | +0.46 |
| **Screening G6PD activity (U/g Hb)** | 10.68 ± 3.18<br>9.10 (8.60–12.30) | 9.72 ± 1.08<br>9.80 (9.00–10.20) | +0.40 |
| **Baseline MAP (mmHg)** | 55.6 ± 5.4<br>57.0 (51.0–60.0) | 51.2 ± 6.9<br>49.0 (48.0–55.0) | +0.71 |
| **Baseline prothrombin time (s)** | 15.12 ± 1.57<br>15.20 (13.70–15.50) | 15.30 ± 1.48<br>15.50 (14.10–16.50) | −0.12 |
| **Day 1 Thompson score** | 4.2 ± 3.8<br>3.0 (1.0–6.0) | 6.6 ± 2.1<br>7.0 (5.0–8.0) | −0.78 |

*Per CONSORT 2025, baseline hypothesis tests are omitted; SMDs quantify arm balance using the pooled SD denominator. G6PD, glucose-6-phosphate dehydrogenase; ITT, intention-to-treat; MAP, mean arterial blood pressure; NAC, N-acetylcysteine; SMD, standardised mean difference.*

### Survival, bedside safety surveillance, and tolerability

All 10 neonates survived to discharge and 1 month (mortality 0/10, 0.0%, exact Clopper–Pearson 95% CI 0.0%–30.8%; 0/5 per arm, 95% CI 0.0%–52.2%) (Table 2). All five NAC neonates completed all six infusions (30/30 doses, 100%), with mean pre-dose MAP maintained at 51.0–58.4 mmHg across Doses 1–6 (placebo: 51.2–62.2 mmHg). No neonate developed refractory hypotension, clinical bleeding, anaphylactoid reactions, or intracranial haemorrhage.

**Table 2.** Bedside safety surveillance, tolerability, and serial prothrombin time monitoring (Safety Set / ITT, N = 10).

| **Safety / Coagulation Endpoint** | **IV NAC (n = 5)** | **Placebo (n = 5)** | **Nominal Comparison / Exact 95% CI** |
|---|---|---|---|
| **Inpatient & 1-month mortality, n (%)** | 0/5 (0.0%) | 0/5 (0.0%) | Per-arm 95% CI 0.0%–52.2%; Overall 0/10 (0.0%–30.8%) |
| **Completion of all 6 infusions, n (%)** | 5/5 (100%) | 4/5 (80%) | 1 placebo stopped after Dose 3 (asymptomatic PT 40.9 s) |
| **Refractory hypotension (stopping rule), n (%)** | 0/5 (0.0%) | 0/5 (0.0%) | — |
| **Transient low MAP (bolus-responsive), n (%)** | 1/5 (20.0%) | 0/5 (0.0%) | Fisher p = 1.0000 (40→65 mmHg at 61 h; completed 6 doses) |
| **Prolonged PT > 18 s (stopping rule), n (%)** | 0/5 (0.0%) | 1/5 (20.0%) | Fisher p = 1.0000 (1 FFP + vit K<sub>1</sub> → PT 15.2 s; no bleed) |
| **Clinical bleeding / intracranial bleed, n (%)** | 0/5 (0.0%) | 0/5 (0.0%) | — |
| **Pre-dose MAP range across Doses 1–6 (mmHg)** | Means 51.0–58.4<br>(min–max 40–69) | Means 51.2–62.2<br>(min–max 42–78) | Haemodynamically stable across active dosing window |
| **Serial PT — 0 h (pre-dose), s** | 15.12 ± 1.57<br>15.20 (13.70–15.50) [n=5] | 15.30 ± 1.48<br>15.50 (14.10–16.50) [n=5] | Exact MWU p = 1.0000; Welch p = 0.8565 |
| **Serial PT — 24 h, s\*** | 15.70 ± 1.07<br>15.80 (15.50–16.50) [n=5] | 20.95 ± 13.36<br>15.00 (13.73–22.23) [n=4] | Exact MWU p = 0.9048; Welch p = 0.4898 |
| **Serial PT — 72 h, s** | 13.50 ± 0.60<br>13.80 (13.40–13.80) [n=5] | 13.65 ± 1.18<br>13.50 (12.80–14.35) [n=4] | Exact MWU p = 0.9048; Welch p = 0.8280 |
| **Serial PT — 120 h, s** | 13.68 ± 0.56<br>13.80 (13.50–13.98) [n=4] | 11.83 ± 1.08<br>12.00 (11.18–12.65) [n=4] | Exact MWU p = 0.0286; Welch p = 0.0327 (all < 18 s) |

*Serial PT values are mean ± SD with median (IQR) below. \*One placebo 24 h PT reading was excluded prior to unblinding due to a documented venous sampling error on the capillary test strip (n = 4); the asymptomatic 40.9 s reading in another placebo infant occurred at 35 h after Dose 3. Mortality CIs are exact Clopper–Pearson. FFP, fresh frozen plasma; MAP, mean arterial pressure; MWU, Mann–Whitney U; PT, prothrombin time.*

One NAC infant had a single transient low-MAP episode (40 mmHg at 61 hours, pre-Dose 5) that rose promptly to 65 mmHg after a saline bolus without triggering the stopping rule, completing all six doses. One placebo infant developed asymptomatic PT prolongation on Day 2 (35 hours, post-Dose 3): CoaguChek Pro II read 40.9 s (INR 3.4; repeat 42.3 s, INR 3.5), confirmed by venous laboratory testing (PT 47.4 s, INR 4.2; PTTK 68.9 s; haematocrit 40%; platelets 326 × 10^9^/L). Doses 4–6 were withheld blinded, and one 15 mL/kg FFP transfusion plus 1 mg intravenous vitamin K_1_ improved PT to 36.6 s (INR 3.1) at 3 hours and normalised it to 15.2 s (INR 1.3), allowing a planned second FFP dose to be withheld. The infant remained haemodynamically stable (MAP 62–77 mmHg) without bleeding on Day 3/10 TfUSS or Day 10 brain MRI. Serial PT stayed below 18 s through 120 hours across all five NAC infants (Table 2); at 120 hours, mean PT was modestly lower in sampled placebo infants than NAC (11.83 ± 1.08 vs. 13.68 ± 0.56 s; exact MWU p = 0.0286), with all values within normal neonatal limits.

### Bedside clinical neurological recovery (Thompson score milestones)

Daily Thompson milestones favoured NAC across all endpoints, although confidence intervals were wide and nominal p-values exceeded 0.05 (Table 3, Figure 2A). Peak Thompson score was lower in NAC than placebo (4.20 ± 3.83 vs. 8.00 ± 2.24; difference −3.80, exact permutation p = 0.1111; Bayesian P[benefit] = 95.0% neutral, 94.5% sceptical), partly reflecting lower Day 1 baseline scores. Clinical seizures occurred in 1/5 (20%) NAC neonates (resolved by Day 3) versus 3/5 (60%) placebo neonates (resolved Days 2–4; Fisher p = 0.5238).

**Figure 2.**
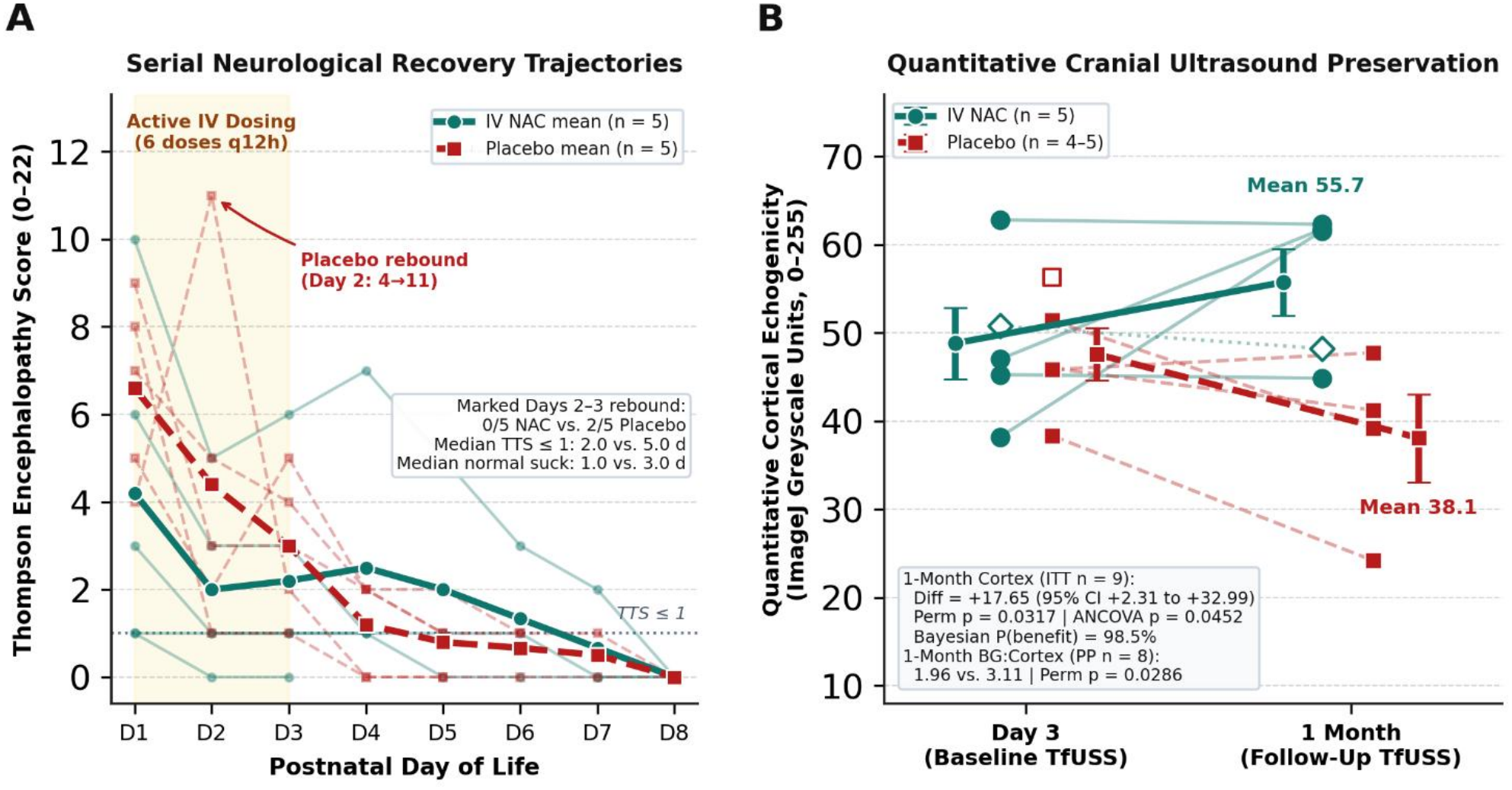
Bedside neurological recovery and quantitative cranial ultrasonography preservation. (A) Individual and arm-mean daily Thompson Encephalopathy Scores (Days 1–8) showing active intravenous dosing (Days 1–3), absence of marked Days 2–3 rebound in NAC versus two placebo rebounds (Day 2: 4 → 11; Day 3: 2 → 5), and faster median resolution to TTS ≤ 1 (2.0 vs. 5.0 days). (B) Paired Day 3 to 1-month quantitative cortical echogenicity trajectories (open diamond = ITT-only NAC neonate; open square = placebo infant without 1-month scan) with arm means ± SEM showing significant 1-month cortical preservation in NAC (ITT difference +17.65 greyscale units, permutation p = 0.0317, Day 3–adjusted ANCOVA p = 0.0452; Bayesian P[benefit] = 98.5%).

**Table 3.**
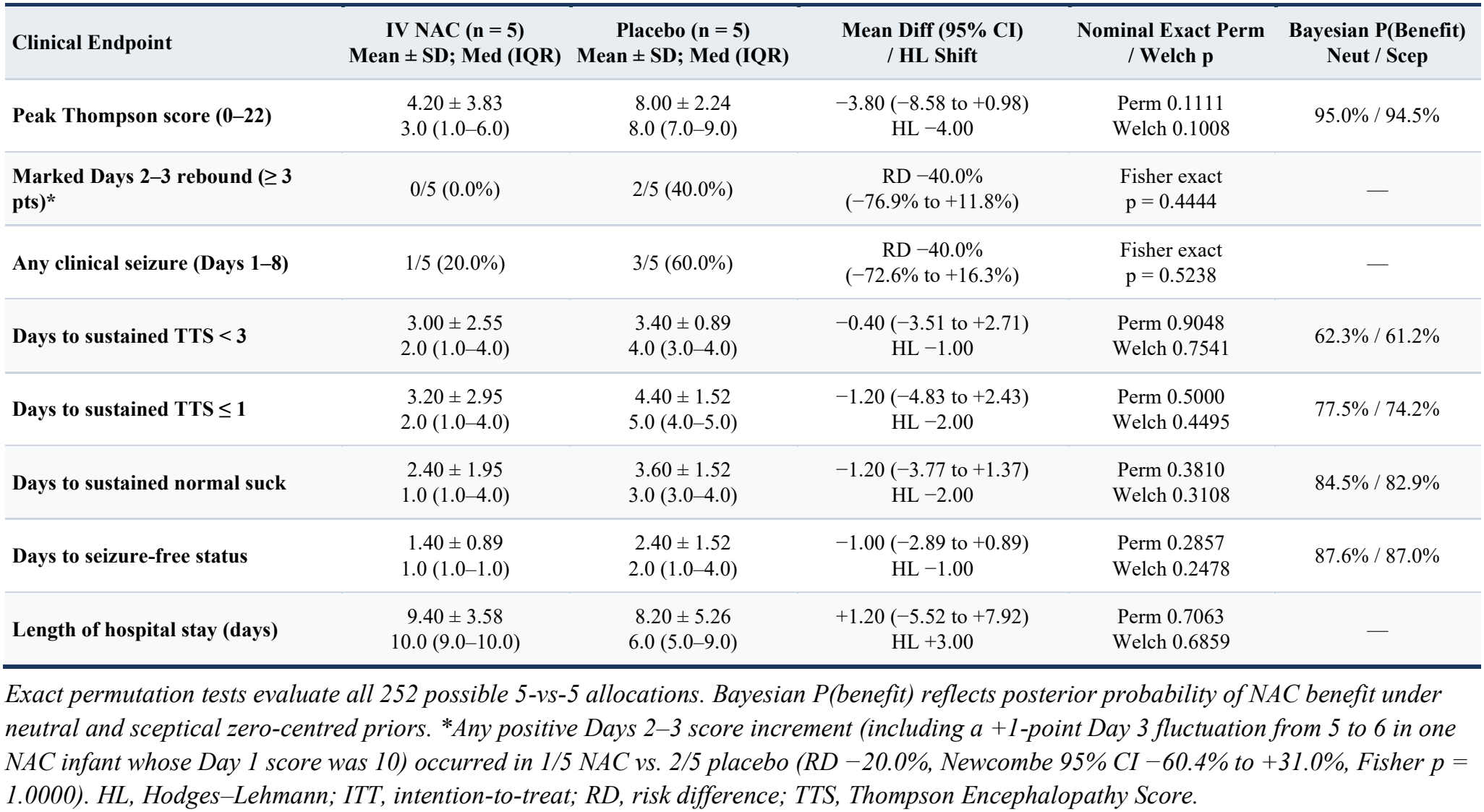
Bedside neurological recovery milestones (Thompson Encephalopathy Score) and hospital stay (ITT, N = 10).

| **Clinical Endpoint** | **IV NAC (n = 5)<br>Mean ± SD; Med (IQR)** | **Placebo (n = 5)<br>Mean ± SD; Med (IQR)** | **Mean Diff (95% CI)<br>/ HL Shift** | **Nominal Exact Perm<br>/ Welch p** | **Bayesian P(Benefit)<br>Neut / Scep** |
|---|---|---|---|---|---|
| **Peak Thompson score (0–22)** | 4.20 ± 3.83<br>3.0 (1.0–6.0) | 8.00 ± 2.24<br>8.0 (7.0–9.0) | −3.80 (−8.58 to +0.98)<br>HL −4.00 | Perm 0.1111<br>Welch 0.1008 | 95.0% / 94.5% |
| **Marked Days 2–3 rebound (≥ 3 pts)\*** | 0/5 (0.0%) | 2/5 (40.0%) | RD −40.0%<br>(−76.9% to +11.8%) | Fisher exact<br>p = 0.4444 | — |
| **Any clinical seizure (Days 1–8)** | 1/5 (20.0%) | 3/5 (60.0%) | RD −40.0%<br>(−72.6% to +16.3%) | Fisher exact<br>p = 0.5238 | — |
| **Days to sustained TTS < 3** | 3.00 ± 2.55<br>2.0 (1.0–4.0) | 3.40 ± 0.89<br>4.0 (3.0–4.0) | −0.40 (−3.51 to +2.71)<br>HL −1.00 | Perm 0.9048<br>Welch 0.7541 | 62.3% / 61.2% |
| **Days to sustained TTS ≤ 1** | 3.20 ± 2.95<br>2.0 (1.0–4.0) | 4.40 ± 1.52<br>5.0 (4.0–5.0) | −1.20 (−4.83 to +2.43)<br>HL −2.00 | Perm 0.5000<br>Welch 0.4495 | 77.5% / 74.2% |
| **Days to sustained normal suck** | 2.40 ± 1.95<br>1.0 (1.0–4.0) | 3.60 ± 1.52<br>3.0 (3.0–4.0) | −1.20 (−3.77 to +1.37)<br>HL −2.00 | Perm 0.3810<br>Welch 0.3108 | 84.5% / 82.9% |
| **Days to seizure-free status** | 1.40 ± 0.89<br>1.0 (1.0–1.0) | 2.40 ± 1.52<br>2.0 (1.0–4.0) | −1.00 (−2.89 to +0.89)<br>HL −1.00 | Perm 0.2857<br>Welch 0.2478 | 87.6% / 87.0% |
| **Length of hospital stay (days)** | 9.40 ± 3.58<br>10.0 (9.0–10.0) | 8.20 ± 5.26<br>6.0 (5.0–9.0) | +1.20 (−5.52 to +7.92)<br>HL +3.00 | Perm 0.7063<br>Welch 0.6859 | — |

*Exact permutation tests evaluate all 252 possible 5-vs-5 allocations. Bayesian P(benefit) reflects posterior probability of NAC benefit under neutral and sceptical zero-centred priors.* **\***​*Any positive Days 2–3 score increment (including a +1-point Day 3 fluctuation from 5 to 6 in one NAC infant whose Day 1 score was 10) occurred in 1/5 NAC vs. 2/5 placebo (RD −20.0%, Newcombe 95% CI −60.4% to +31.0%, Fisher p = 1.0000). HL, Hodges–Lehmann; ITT, intention-to-treat; RD, risk difference; TTS, Thompson Encephalopathy Score.*

No NAC neonate experienced a clinically marked secondary neurological rebound (≥ 3-point surge returning to or exceeding Day 1 severity) on Days 2–3, versus 2/5 (40%) placebo neonates (Day 1 = 4 → Day 2 = 11 [+7]; Day 2 = 2 → Day 3 = 5 [+3]; RD −40.0%, Newcombe 95% CI −76.9% to +11.8%, Fisher p = 0.4444). One NAC infant (Day 1 score 10) had a minor +1-point Day 3 fluctuation (5 → 6 → 7 on Day 4, remaining below baseline) before resolving to 0 by Day 8 (any Days 2–3 increment: 1/5 vs. 2/5, p = 1.0000). Median days to sustained Thompson score < 3 (2.0 vs. 4.0), score ≤ 1 (2.0 vs. 5.0; P[benefit] = 77.5%), normal suckling (1.0 vs. 3.0; P[benefit] = 84.5%), and seizure freedom (1.0 vs. 2.0; P[benefit] = 87.6%) were shorter in NAC; log-rank tests showed no significant separation (all p ≥ 0.1721). Hospital stay was comparable (9.40 vs. 8.20 days; permutation p = 0.7063), and PP estimates mirrored ITT.

### Quantitative transfontanelle cranial ultrasonography and brain MRI

All 10 neonates completed Day 3 TfUSS, 8 completed Days 8–14 TfUSS (5 NAC [one scanned Day 14 post-discharge], 3 Placebo), and 9 completed 1-month TfUSS (5/5 NAC, 4/5 Placebo; one placebo family missed post-discharge scans) (Table 4, Figure 2B). Day 3 BG echogenicity, cortical echogenicity, BG:Cortex ratio, and ACA RI were closely balanced between arms (all p ≥ 0.2857).

**Table 4.** Quantitative transfontanelle cranial ultrasonography (Days 3, 8–14, and 1 month), Day 3–adjusted ANCOVA, and Days 8–14 brain MRI.

| **Neuroimaging Parameter** | **IV NAC<br>Mean ± SD; Med (IQR)** | **Placebo<br>Mean ± SD; Med (IQR)** | **Unadjusted Diff (95% CI)<br>/ ANCOVA Adj Diff** | **Nominal Perm / Welch<br>/ ANCOVA p** | **Bayesian P(Benefit)<br>Neut / Scep** |
|---|---|---|---|---|---|
| **Day 3 Basal ganglia echo** | 100.93 ± 28.23<br>108.2 (82.8–114.2) [n=5] | 105.19 ± 32.63<br>113.8 (72.3–121.3) [n=5] | −4.26 | MWU 0.8413<br>Welch 0.8309 | — |
| **Day 3 Cortical echo** | 48.82 ± 9.06<br>47.0 (45.3–50.8) [n=5] | 47.59 ± 6.74<br>46.0 (45.8–51.4) [n=5] | +1.24 | MWU 1.0000<br>Welch 0.8130 | — |
| **Day 3 BG:Cortex ratio** | 2.07 ± 0.49<br>1.76 (1.72–2.52) [n=5] | 2.24 ± 0.71<br>2.36 (1.87–2.48) [n=5] | −0.17 | MWU 0.8413<br>Welch 0.6751 | — |
| **Days 8–14 Cortical echo** | 50.53 ± 15.59<br>42.3 (39.9–62.0) [n=5] | 43.84 ± 10.04<br>47.3 (39.9–49.5) [n=3] | +6.69 | MWU 0.7857<br>Welch 0.4895 | — |
| **1-Month Basal ganglia echo** | 115.60 ± 11.60<br>113.2 (109.2–116.3) [n=5] | 113.51 ± 16.82<br>111.2 (99.9–124.9) [n=4] | +2.09 | MWU 0.7302<br>Welch 0.8407 | — |
| **1-Month Cortical echo (ITT)** | **55.74 ± 8.49<br>61.6 (48.2–61.8) [n=5]** | **38.09 ± 9.97<br>40.2 (35.4–42.9) [n=4]** | **+17.65 (+2.31 to +32.99)<br>ANCOVA +16.38 (+0.49 to +32.26)** | **Perm 0.0317 \| Welch 0.0306<br>ANCOVA 0.0452** | **98.5% / 99.2%** |
| **1-Month Cortical echo (PP)** | **57.62 ± 8.51<br>61.7 (57.4–61.9) [n=4]** | **38.09 ± 9.97<br>40.2 (35.4–42.9) [n=4]** | **+19.53 (+3.40 to +35.66)<br>ANCOVA +18.29 (+0.83 to +35.75)** | **Perm 0.0571 \| Welch 0.0254<br>ANCOVA 0.0431** | **98.7% / 99.4%** |
| **Δ Cortex (Day 3 → 1M, ITT)** | +6.92 ± 11.51<br>−0.4 (−0.5 to +14.7) [n=5] | −7.31 ± 7.37<br>−8.5 (−12.7 to −3.1) [n=4] | +14.22 (−0.84 to +29.29)<br>HL +12.30 | Perm 0.1032<br>Welch 0.0607 | 97.0% / 97.1% |
| **1-Month BG:Cortex ratio (ITT)** | 2.13 ± 0.47<br>1.88 (1.84–2.43) [n=5] | 3.11 ± 0.72<br>2.89 (2.56–3.44) [n=4] | −0.98 (−2.06 to +0.10)<br>ANCOVA −0.88 (−2.00 to +0.24) | Perm 0.0556 \| Welch 0.0667<br>ANCOVA 0.1038 | 96.7% / 98.0% |
| **1-Month BG:Cortex ratio (PP)** | **1.96 ± 0.33<br>1.86 (1.80–2.02) [n=4]** | **3.11 ± 0.72<br>2.89 (2.56–3.44) [n=4]** | **−1.15 (−2.23 to −0.06)<br>ANCOVA −1.17 (−2.52 to +0.18)** | **Perm 0.0286 \| Welch 0.0422<br>ANCOVA 0.0758** | **97.9% / 99.5%** |
| **Day 3 / 1-Month ACA RI** | 0.58 ± 0.09 [n=4]<br>0.70 ± 0.06 [n=5] | 0.66 ± 0.08 [n=5]<br>0.66 ± 0.11 [n=3] | — | MWU 0.2857<br>/ 0.7857 | — |
| **Days 8–14 Brain MRI (7 domains)** | 4/5 (80%) — all normal<br>(PLIC preserved, DWI−) | 2/5 (40%) — all normal<br>(PLIC preserved, DWI−) | 6/10 completed<br>(4 declined travel) | — | — |

*Exact permutation tests evaluate 126 allocations (ITT, 5 vs. 4) and 70 allocations (PP, 4 vs. 4). Day 3–adjusted ANCOVA models explain R<sup>2</sup> = 0.59 (ITT) and 0.65 (PP) for 1-month cortical echogenicity, and R<sup>2</sup> = 0.49 (ITT) and 0.58 (PP) for 1-month BG:Cortex ratio. ACA RI, anterior cerebral artery resistive index; BG, basal ganglia; DWI, diffusion-weighted imaging; HL, Hodges–Lehmann; ITT, intention-to-treat; PLIC, posterior limb of the internal capsule; PP, per-protocol.*

By 1 month, quantitative cortical echogenicity diverged significantly between arms. In ITT (n = 9), NAC-treated neonates showed higher 1-month cortical echogenicity than placebo (55.74 ± 8.49 vs. 38.09 ± 9.97 units; difference +17.65, 95% CI +2.31 to +32.99; Welch p = 0.0306; exact permutation p = 0.0317; Bayesian P[benefit] = 98.5% neutral, 99.2% sceptical), confirmed in Day 3–adjusted ANCOVA (+16.38 units, 95% CI +0.49 to +32.26, p = 0.0452, R^2^ = 0.59). Day 3-to-1-month cortical change averaged +6.92 ± 11.51 units in NAC versus −7.31 ± 7.37 in placebo (three of four placebo infants declining by −4.75 to −14.18 units; Welch p = 0.0607; P[benefit] = 97.0%). Whereas 1-month BG echogenicity stayed comparable (115.60 vs. 113.51 units, p = 0.7302), 1-month BG:Cortex ratio was lower in NAC (ITT: 2.13 vs. 3.11, permutation p = 0.0556, P[benefit] = 96.7%; PP [n = 8]: 1.96 vs. 3.11, difference −1.15, 95% CI −2.23 to −0.06, permutation p = 0.0286, Welch p = 0.0422, P[benefit] = 97.9% / 99.5%). Per-protocol 1-month cortical ANCOVA also strengthened (+18.29 units, 95% CI +0.83 to +35.75, p = 0.0431, R^2^ = 0.65). One-month ACA RI normalised in both arms (0.70 vs. 0.66, p = 0.7857).

Six neonates (4/5 NAC, 2/5 Placebo) completed Days 8–14 brain MRI; four families declined inter-hospital travel after recovery (one fearing sedation despite the non-sedated protocol). All six MRIs were normal across all seven domains (cortex, white matter, basal ganglia, thalami, preserved PLIC T1 signal, absent DWI/ADC abnormalities).

### Empirical sample-size benchmarks for a proof-of-concept scale-up trial

Using the observed pooled 1-month cortical SD of 9.26 greyscale units and Day 3-to-1-month correlation of r = 0.384 (ANCOVA variance reduction 1 − r^2^ = 0.85), Table 5 provides per-arm sample sizes across conservative target differences (6–12 units, 35%–70% of the observed pilot difference) to guide quantitative neuroimaging powering in a proof-of-concept scale-up trial.

**Table 5.** Empirical per-arm sample-size benchmarks for a proof-of-concept trial powered on 1-month quantitative cortical echogenicity (two-sided α = 0.05; observed pooled SD = 9.26 units, Day 3-to-1-month r = 0.384).

| **Target Mean Difference<br>(Greyscale Units)** | **Unadjusted<br>80% Power (Per Arm)** | **Unadjusted<br>90% Power (Per Arm)** | **Day 3–Adjusted ANCOVA<br>80% Power (Per Arm)** | **Day 3–Adjusted ANCOVA<br>90% Power (Per Arm)** |
|---|---|---|---|---|
| **6 units** | 39 | 51 | 33 | 44 |
| **8 units** | 23 | 30 | 19 | 25 |
| **10 units** | 15 | 20 | 13 | 17 |
| **12 units** | 11 | 14 | 9 | 12 |

*Assumes 1:1 randomisation and complete 1-month TfUSS follow-up. Because the pooled SD is estimated from a small pilot sample (n = 9), scale-up planning should allow for variance uncertainty alongside a 15%–20% attrition buffer. A definitive efficacy trial powered primarily on 12–24-month survival without neurodevelopmental impairment will require a substantially larger sample size, within which 1-month quantitative TfUSS can serve as a well-powered structural co-primary or secondary endpoint.*

## Discussion

In this six-centre, double-blind, Seed-phase pilot RCT across Ogun State, Nigeria, standalone intravenous N-acetylcysteine (25 mg/kg every 12 hours for six doses under normothermic care) was safe, well tolerated, and feasible across tertiary teaching and secondary-level hospitals. All 10 neonates survived to discharge and 1 month, every NAC infant completed all six infusions without drug-attributable refractory hypotension or coagulopathy, bedside Thompson milestones consistently favoured NAC, and 1-month quantitative cranial ultrasonography demonstrated significantly higher cortical echogenicity and lower per-protocol BG:Cortex ratios in NAC.

### Bedside safety and tolerability under normothermic care

Two potential toxicities – anaphylactoid hypotension and coagulopathy – warrant active surveillance during neonatal NAC infusions. Our safety bundle pairing 4-hourly MAP monitoring with serial capillary PT testing and explicit stopping rules worked reliably across centres. No NAC neonate developed refractory hypotension, clinical bleeding, intracranial haemorrhage, or PT > 18 s through 120 hours; the single transient low-MAP episode (40 mmHg at 61 hours) resolved promptly after a saline bolus (65 mmHg) without interrupting dosing. The sole event triggering the coagulation stopping rule (asymptomatic PT 40.9 s at 35 hours, laboratory PT 47.4 s, normalising to 15.2 s after one FFP transfusion and vitamin K_1_) occurred in the placebo arm, underscoring why blinded controls are essential to separate asphyxia-related hepatic coagulopathy from drug toxicity. These findings extend the neonatal safety profile of NAC observed alongside cooling in North America [14–16] to standalone normothermic care in West Africa.

### Neurological recovery and quantitative cranial ultrasonography

Although a 10-neonate pilot is underpowered for definitive clinical efficacy, directional consistency across bedside endpoints is encouraging: median time to sustained Thompson score ≤ 1 was 3 days shorter in NAC (2.0 vs. 5.0 days), normal suckling returned 2 days earlier (1.0 vs. 3.0 days), clinical seizures were less frequent (20% vs. 60%), and marked Days 2–3 rebound in Thompson scores occurred in two placebo infants versus zero NAC infants. Because NAC neonates started with lower Day 1 scores (SMD −0.78), unadjusted peak-score differences require cautious interpretation.

In contrast, Day 3 quantitative TfUSS parameters were closely matched across arms (cortical echogenicity 48.82 vs. 47.59 units; BG:Cortex ratio 2.07 vs. 2.24), strengthening confidence in the 1-month divergence. After hypoxic-ischaemic injury, sustained deep grey hyper-echogenicity relative to cortical parenchyma elevates the BG:Cortex ratio and tracks subacute oedema, gliosis, or laminar cortical injury [21]. At 1 month, cortical echogenicity was 17.65 units higher in NAC (permutation p = 0.0317; Bayesian P[benefit] = 98.5%) and remained significant in Day 3–adjusted ANCOVA (+16.38 units, p = 0.0452; PP +18.29, p = 0.0431), alongside a lower per-protocol BG:Cortex ratio (1.96 vs. 3.11; permutation p = 0.0286). Bedside TfUSS quantified in open-source ImageJ/Fiji [20] therefore offers a sensitive, scalable structural outcome where MRI access is limited – reflected in our 90% 1-month TfUSS completion versus 60% Days 8–14 MRI completion due to parental travel and sedation concerns.

Longitudinal plasma oxidative-stress and inflammatory biomarker outcomes from this cohort are reported in a separate companion manuscript.

### Operational lessons, strengths, and limitations

Closing this Seed phase on its administrative date yielded three practical scale-up lessons. First, restricting eligibility to inborn neonates with cord blood gases within 60 minutes sharply curtailed accrual: referral hospitals with skilled birth attendants and neonatologists prevent most severe inborn asphyxia – making delivery-room presentations infrequent enough that 11 cases were missed through delayed duty-resident alerts and two died of profound asphyxia before enrolment completed – whereas most moderate-to-severe HIE presents via outborn referrals from primary health centres, private clinics, and traditional birth homes. Adopting a hub-and-spoke referral model enrolling outborn and inborn neonates using a blood-gas-free clinical admission rule (documented 5-minute Apgar score < 6 plus early Thompson score > 3, capturing 7 of our 10 Seed neonates and enriching for moderate-to-severe HIE) will be essential across secondary hospitals. Furthermore, in a prospective Sagamu cohort of 72 newborns referred with severe perinatal asphyxia, median admission age was 24.5 hours: only 25.0% arrived within 6 hours, while another 25.0% presented between 6 and 24 hours [26]. Pragmatically extending recruitment to 12 hours (or up to 24 hours with randomisation stratified by postnatal age at treatment initiation) will therefore be critical to capture outborn referrals while balancing biological timing against late-presenter dilution.

Second, our audit supports focused protocol refinements: automated dosing-weight checks, central PT-strip stock control, locked gain presets across any additional ultrasound units deployed at scale, and replacing the conservative Seed coagulation cutoff (PT > 18 s) with a more clinically specific threshold (such as confirmed INR > 2.5) to test whether routine point-of-care PT strips can be safely omitted in uncomplicated care. Because 25 mg/kg every 12 hours was adapted from cooled HIE cohorts with slower clearance [15,16], a staged scale-up trial under independent Data Safety and Monitoring Board oversight should also evaluate whether a normothermia-adjusted step-up dose (e.g., 40 mg/kg every 12 hours) enhances neuroprotection while preserving safety.

Third, our ANCOVA power table shows that detecting a conservative 8- to 10-unit 1-month cortical preservation with 80%–90% power requires 13 to 25 evaluable neonates per arm (~35–60 total after attrition). This offers a well-powered early structural endpoint to pair with inpatient survival and 12–24-month neurodevelopmental outcomes (using the Ibadan Simplified Developmental Scale or Bayley Scales of Infant and Toddler Development), recognising that the 12–24-month clinical endpoint will determine overall sample size in a definitive efficacy trial.

Strengths include multicentre double-blinding with central pharmacy allocation, uniform bedside MAP and PT surveillance, prospective REDCap capture, 100% survival, single-unit cranial ultrasound acquisition with locked gain presets and blinded quantitative ImageJ/Fiji analysis, and conservative small-sample inference.

Important limitations include the following: First, the small, randomised cohort (N = 10) limits precision, allowed chance baseline imbalance on Day 1 Thompson score, and precludes confirmatory efficacy claims; all p-values are nominal and unadjusted [18]. Second, because pre-consent delivery-room screen-fails were not logged centrally in REDCap, missed-notification counts represent site-audit figures; additionally, 40% of families declined inter-hospital MRI travel, and all six completed MRIs were normal in this inborn cohort. Third, 1-month quantitative TfUSS is a subacute structural surrogate rather than a long-term neurodevelopmental outcome, requiring extended follow-up.

## Conclusions

In this multicentre, double-blind, Seed-phase pilot trial in Ogun State, Nigeria, six 12-hourly infusions of standalone intravenous N-acetylcysteine (25 mg/kg) under normothermic care were safe, well tolerated, and feasible across tertiary and secondary hospitals, achieving 100% survival without drug-attributable refractory hypotension or coagulopathy. NAC-treated neonates showed significantly higher 1-month quantitative cortical echogenicity and lower per-protocol BG:Cortex ratios alongside directionally faster bedside neurological recovery. These safety, operational, and variance benchmarks justify and inform an expanded hub-and-spoke multicentre proof-of-concept trial incorporating 12–24-month neurodevelopmental follow-up in sub-Saharan Africa.

## Supporting information

CONSORT Pilot Trial Checklist

## Declarations

## Acknowledgements

We sincerely thank the parents and families across all six participating Ogun State hospitals, together with the Medical Directors of OAH, SHH, and SHA (Dr. Olugbenga Taiwo, Dr. Gregory Arifalo, and Dr. Bababunmi Osinaike, respectively, and their hospital teams), NICU/SCBU nurses, clinical trial research assistants, hospital pharmacists (Blessing Amaike, Blessing Ekpo, Busayo Otusanya), paediatric and obstetric resident doctors (Dr. Motunrayo Bright, Dr. Adebukonla Adedayo, Dr. Taofeek Ajibola, Dr. Kehinde Ogunlesi, Dr. Taiwo Adenuga), senior registrars in the Department of Radiology, BUTH (Dr. Aniekeme Bassey, Dr. Wale Olajide, and Dr. Hannah Emike-Akpan), radiographers, and laboratory staff at BUTH, OOUTH, FMC Abeokuta, SHH Lantoro, OAH Ijemo, and State Hospital Ijaye. An artificial intelligence coding and language assistant (Google Gemini) assisted in drafting statistical verification scripts and language editing; all statistical analyses were independently executed and verified by the investigators in IBM SPSS Statistics v31.0 and R v4.6.1, who take full responsibility for the integrity and accuracy of the data and manuscript.

## Contributors

Conceptualisation: VAA, IOFD, TAO, AOA, JOI, AAA, AA, AO, FCO, JKR. Methodology: VAA, IOFD, TAO, AOA, JOI, AAA, AA, AO, KSO, OAAb, OAAn, MUT, AOD, FCO, JKR. Clinical investigation, safety oversight, and neuroimaging: VAA, IOFD, TAO, AOA, JOI, AAA, AO, OAAb, OAAn, MUT, AOD, OEJ, AMA, IOO, OFS, OFO, FAG. Data curation and formal analysis: VAA, OAAn, MUT, KSO, AOD. Funding acquisition and supervision: VAA, IOFD, TAO, OAAb, AA, JKR. Writing – original draft: VAA. Writing – review and editing: all authors read and approved the final manuscript. VAA acts as guarantor.

## Ethics approval

Statewide ethical approval covering all six hospitals was obtained from the Ogun State Health Research Ethics Committee (OGHREC/467/2025/931/APP), alongside institutional approvals from BUHREC (007/25NB), OOUTH HREC (OOUTH/HREC/04/0015/E259/2025AP), FMCA HREC (FMCA/470/HREC/01/2025/76), and SHH HREC (SHH/EC/EA/01/04/25). Written proxy informed consent was obtained from parents or legal guardians.

## Patient consent for publication

Not applicable (no identifiable patient images or case details are included).

## Data availability statement

De-identified study documentation, statistical verification scripts (IBM SPSS Statistics v31.0 and R v4.6.1), and the archival study protocol are openly available on Zenodo under a Creative Commons Attribution 4.0 (CC BY 4.0) licence (DOI: 10.5281/zenodo.25033633). Because the randomised cohort comprises 10 critically ill neonates recruited across six regional hospitals, the de-identified clinical and neuroimaging dataset is deposited on Zenodo under Restricted Access (DOI: 10.5281/zenodo.25036165) to prevent indirect re-identification; access will be granted promptly to qualified researchers upon reasonable request and institutional ethics confirmation via Zenodo or the corresponding author.

