## Supplementary material for "Intravenous N-acetylcysteine for term perinatal asphyxia in Nigeria: a multicentre, double-blind, randomised, placebo-controlled pilot trial": CONSORT Pilot Trial Checklist

### CONSORT 2010 Extension to Randomised Pilot and Feasibility Trials (Aligned with CONSORT 2025)

| Section / Topic | Item | CONSORT Pilot / Feasibility Checklist Requirement | Reported on Page No. (and Section) |
| --- | --- | --- | --- |
| **Title and abstract** | **1a** | Identification as a pilot or feasibility randomised trial in the title | Page 1 (Title page) |
| | **1b** | Structured summary of pilot trial design, methods, results, and conclusions | Pages 1–2 (Abstract, structured format; 237 words) |
| **Introduction** | **2a** | Scientific background and explanation of rationale for future definitive trial | Pages 2–3 (Introduction, paragraphs 1–3) |
| | **2b** | Specific objectives or research questions for pilot trial | Page 3 (Introduction, paragraph 4) |
| **Methods — Trial design** | **3a** | Description of pilot trial design including allocation ratio (1:1) | Pages 4–5 (Methods — Study design & Randomisation) |
| | **3b** | Important changes to methods after pilot trial commencement with reasons | Pages 4, 6–7 (Methods — Sample size [administrative Seed close]; Results — operational deviations) |
| **Methods — Participants** | **4a** | Eligibility criteria for participants (incl. G6PD $< 4.8$ U/g Hb exclusion) | Page 4 (Methods — Participants, randomisation, and blinding) |
| | **4b** | Settings and locations where the data were collected | Page 4 (Methods — Study design, six Ogun State hospitals) |
| | **4c** | How participants were identified and consented | Page 4 (Methods — Study design & Participants) |
| **Methods — Interventions** | **5** | Interventions for each group with sufficient details to allow replication | Page 5 (Methods — Interventions, bedside safety monitoring) |
| **Methods — Outcomes** | **6a** | Completely defined prespecified assessments (safety, Thompson, single-unit locked-gain TfUSS, Days 8–14 MRI) | Pages 5–6 (Methods — Interventions & Outcome measures) |
| | **6b** | Any changes to pilot trial assessments after commencement | Pages 6, 12 (Methods — Sample size [early Seed close]; Results — MRI transport attrition) |
| | **6c** | Prespecified criteria used to judge whether/how to proceed with future definitive trial | Pages 14–16 (Results — Empirical sample-size benchmarks, Table 5 [Page 14]; Discussion — Operational lessons [Pages 15–16]) |
| **Methods — Sample size** | **7a** | Rationale for numbers in the pilot trial (initial 27/arm with 22% attrition → blinded midterm longitudinal $\rho$ re-estimation to 14/arm [28 total] on PACTR → administrative close at $N = 10$) | Page 6 (Methods — Sample size and statistical analysis) |
| | **7b** | Explanation of any interim analyses and stopping guidelines | Page 5 (Methods — Bedside safety stopping rules: MAP $< 40$ mmHg, PT $> 18$ s) |
| **Methods — Randomisation** | **8a–b** | Sequence generation method and type of randomisation (permuted blocks 4 & 6) | Pages 4–5 (Methods — Participants, randomisation, and blinding) |
| | **9** | Allocation concealment mechanism (central telephone allocator to hospital pharmacist) | Page 5 (Methods — Participants, randomisation, and blinding) |
| | **10** | Who generated sequence, enrolled participants, and assigned interventions | Pages 4–5 (Methods — Participants, randomisation, and blinding) |
| **Methods — Blinding** | **11a–b** | Who was blinded after assignment and similarity of identical saline syringes | Page 5 (Methods — Participants, randomisation, and blinding) |
| **Methods — Statistical** | **12** | Methods used to address each pilot objective (SMDs, exact CIs, permutation, ANCOVA, Bayes) | Page 6 (Methods — Sample size and statistical analysis) |
| **Results — Participant flow** | **13a–b** | Numbers identified (25), not randomised (15: 1 criteria not met, 1 declined consent, 2 died $< 4$ h, 11 missed alerts), randomised (10), followed, and analysed | Pages 6–7 & Figure 1 on Page 9 (Results — Recruitment; embedded CONSORT flow diagram) |
| **Results — Recruitment** | **14a–b** | Dates defining periods of recruitment and follow-up; why pilot trial ended | Pages 4, 6–7 (Methods — Study design; Results — Recruitment) |
| **Results — Baseline data** | **15** | Baseline demographic and clinical characteristics for each group (with SMDs) | Pages 7–8 (Results — Table 1) |
| **Results — Numbers analysed** | **16** | Number of participants in each analysis (ITT $N=10$, PP $N=9$, 1M TfUSS $n=9/8$) | Pages 7–13 & Figure 1 on Page 9 (Results — Tables 1–4; embedded Figure 1) |
| **Results — Outcomes** | **17** | For each objective, results with estimates of uncertainty (95% CIs, exact perm, Bayes) | Pages 9–14 & Figure 2 on Page 13 (Results — Tables 2–5; embedded Figure 2) |

| Section / Topic | Item | CONSORT Pilot / Feasibility Checklist Requirement | Reported on Page No. (and Section) |
| --- | --- | --- | --- |
| **Results — Ancillary** | **18** | Per-protocol sensitivity analyses and Day 3 baseline-adjusted ANCOVA | Pages 12–13 (Results — Table 4 & text) |
| **Results — Harms** | **19** | All important harms or unintended effects in each group (transient low MAP, prolonged PT) | Pages 9–10 (Results — Survival, bedside safety & Table 2) |
| **Discussion — Limitations** | **20** | Pilot trial limitations, sources of bias, and imprecision | Pages 15–16 (Discussion — Operational lessons, strengths, and limitations) |
| **Discussion — Generalisability** | **21** | Generalisability of pilot trial methods and findings to future definitive trial | Pages 15–16 (Discussion — Operational lessons, Hub-and-Spoke outborn scale-up) |
| **Discussion — Interpretation** | **22** | Interpretation consistent with pilot objectives, balancing harms and signals | Pages 14–17 (Discussion & Conclusions) |
| **Other information** | **23–26** | Trial registration (PACTR202409657658949), archival protocol & data availability (Zenodo), funding, ethics | Pages 1, 17–18 (Title page & Declarations: registration, protocol/data on Zenodo, funding, ethics) |

**Note:** Page numbers refer to the uploaded 19-page medRxiv preprint PDF (Title page = Page 1; Abstract & Summary Box = Pages 1–2; Main text, Tables 1–5, embedded Figures 1–2 [Pages 9 and 13], Declarations, and References = Pages 2–19; if Table 1 starts on a new page, Table 1 occupies Page 8 intact with Pages 9–19 unchanged).
*Citations:* Eldridge SM, et al. CONSORT 2010 statement: extension to randomised pilot and feasibility trials. BMJ 2016;355:i5239; Hopewell S, et al. CONSORT 2025 statement. BMJ 2025;389:e081123.
